# Social and Behavioral Drivers of Intention to Vaccinate among Caregivers of Children 12-23 months of Age in Uganda, August to September 2024

**DOI:** 10.64898/2026.12.19.26370966

**Authors:** Nasif Matovu, Brian Boneventure Kawere, Yasiini Nuwamanya, Daniel Kiiza, Duncan Matovu, Ivan Segawa, Sharon Namasambi, Annet Namusisi, Emmanuel Okiror, Pauline Achom, Richard Migisha, Benon Kwesiga, Sarah Nakimuli, Maureen Kesande, Yvette Wibabara, Dathan M Byonanebye, Francis Kakooza, Brenda Nakafeero Ssimbwa, Fred Nsubuga, Immaculate Ampeire, Rita Atugonza, Michael Baganizi, Daniel Kadobera, Alex Riolexeus Ario

## Abstract

**Introduction:** Although basic vaccine coverage among children aged 12-23 months in Uganda increased from 55% to 63% between 2016 and 2022, there is still vaccine-specific hesitancy and regional disparities in vaccination coverage. We estimated the proportion of caregivers of children aged 12-23 months who intended to vaccinate their children with all recommended vaccines and determined the factors associated with intention to vaccinate in Uganda, August to September 2024.

**Methods:** We conducted a cross-sectional survey between August and September 2024 across Uganda’s 15 health sub-regions. We used a multistage sampling design, with one district randomly selected per region, enumeration areas selected using probability proportional to size, followed by systematic household sampling and random selection of one eligible child per household. We adapted the WHO Behavioral and Social Drivers (BeSD) framework for our questionnaire. Weighted prevalence estimates were calculated, and modified Poisson regression with standard errors accounting for clustering was applied to generate crude and adjusted prevalence ratios (PRs) with 95% confidence intervals (CIs).

**Results:** We enrolled 2,254 caregivers; 94.6% were female, with a median age of 28 years (IQR: 23-34); 92.6% had at least some primary education. Overall, 90.5% (95% CI: 87.9-92.5) intended to vaccinate their children with all recommended vaccines, ranging from 81.8% (Kampala) to 100% (Kigezi). Intention was higher among caregivers who trusted health workers (aPR=1.28, 95% CI: 1.08-1.53), those with positive family norms (aPR=1.17, 95% CI: 1.03-1.33), and rural compared with Kampala residents (aPR=1.08, 95% CI: 1.01-1.17), and lower among primary caregivers (aPR=0.92, 95% CI: 0.87-0.97). Confidence in vaccine safety was of borderline significance after adjustment (aPR=1.13, 95% CI: 1.00-1.27).

**Conclusion:** Intention to vaccinate was high among caregivers surveyed across Uganda’s 15 health regions and was associated with trust in health workers, positive family norms, and rural residence, and was lowest in Kampala. Strengthening caregivers’ trust and confidence in vaccine safety through health workers and trusted community gatekeepers, enhancing health-worker communication skills, and implementing context-specific demand-generation strategies, particularly in urban settings, are critical to sustaining and translating this intention into improved vaccination uptake.

## INTRODUCTION

Vaccination remains one of the most effective public health interventions, preventing an estimated 3.5-5 million deaths annually among children from vaccine-preventable diseases (VPDs) (1). Despite these gains, achieving and maintaining optimal vaccination coverage of ≥90% remains a challenge in low- and middle-income countries (2, 3). The Uganda National Expanded Program on Immunization (UNEPI) has made substantial progress in childhood vaccination, with national coverage for key antigens such as the third dose of the pentavalent vaccine (Diphtheria-Pertussis-Tetanus, *Haemophilus influenzae type b* and Hepatitis B) reaching 80% by 2022. However, the Uganda Demographic and Health Surveys indicate persistent regional disparities and only marginal improvements in the proportion of children aged 12-23 months who received all basic vaccinations from 55% in 2016 to 63% in 2022 (4). Four of Uganda’s fifteen sub-regions reported coverage below 80%, while only one achieved the national target of 90% (4). This gap is particularly concerning given Uganda’s commitment to the Immunization Agenda 2030, which targets a 50% reduction in ‘zero-dose children’ and a 90% coverage of essential childhood vaccines by 2030. A ‘zero-dose child’ is defined as a child under 1 year of age who has not received the first dose of a diphtheria-tetanus-pertussis vaccine (5).

The suboptimal coverage is due to persistent barriers to vaccination access, including long distances to immunization centers, language barriers, and socioeconomic inequities that leave disadvantaged populations disproportionately under-vaccinated (3, 6). Behavioral and social barriers, such as vaccine-related beliefs, sociocultural norms, misinformation, low perceived risk of VPDs, limited trust in health systems, and vaccine fatigue, further undermine efforts to achieve universal immunization coverage (6, 7).

Globally, vaccine hesitancy is recognized as a complex phenomenon driven by multiple factors (8, 9). These drivers are also prevalent in Sub-Saharan Africa, although shaped by local sociocultural and health system contexts (10). In Uganda, a recent country-specific study about vaccine hesitancy in the context of childhood vaccines found that caregiver reluctance to accept newly-introduced vaccines is heavily shaped by fear of side effects, misconceptions, and communication barriers (11, 12)

In recent years, Uganda has expanded its immunization schedule to protect against 14 VPDs, adding the malaria and yellow fever vaccines, the Hepatitis B birth dose vaccine, and the second dose of the measles-rubella vaccine (13-15). While these introductions are essential for reducing the burden of VPDs, they increase the number of recommended contacts within the routine immunization program and may contribute to challenges with vaccination completion as caregivers struggle with competing household demands (7).

To address persistent immunization gaps, Uganda has implemented strategies to strengthen both demand generation and service delivery. These include strengthening community-based outreach through Village Health Teams (VHTs), integration of immunization services with other maternal and child health services, use of defaulter tracking and reminder systems, and targeted risk communication and community engagement to address misinformation and build vaccine confidence (2, 5, 16). Additionally, they have implemented microplanning approaches that prioritize high-risk and underserved populations, including urban poor and remote rural communities (17). However, effective targeting of these interventions requires a clearer understanding of the behavioral and social factors influencing caregivers’ vaccination. The World Health Organization (WHO) developed the Behavioral and Social Drivers (BeSD) framework to support assessment of factors influencing vaccination behavior (16). This framework outlines four interrelated domains influencing vaccination behavior: thinking and feeling, social processes, motivation (intention), and practical issues (16). Applying this framework can help policymakers distinguish caregivers who lack intention to vaccinate from those who intend to vaccinate but face structural or practical barriers (18). This distinction is important because the interventions needed to improve vaccine confidence may differ from those required to improve access and service delivery (19).

Although studies in Uganda have examined childhood vaccine uptake and caregiver hesitancy (20), nationally representative evidence on caregivers’ intention to vaccinate using the BeSD framework remains limited. We estimated the proportion of caregivers of children aged 12-23 months who intended to complete their children’s recommended vaccinations and identified the associated social and behavioral drivers in Uganda in 2024. The findings will inform interventions to strengthen demand where intention is low and improve service delivery where intention is high but practical barriers remain.

## METHODS

### Study design and setting

We conducted a cross-sectional study across all 15 demographic sub-regions of Uganda as defined by the Uganda Bureau of Statistics (UBOS). Uganda provides routine childhood immunization services free of charge through UNEPI using fixed-site and outreach delivery strategies. At the time of the survey, the national immunization schedule included vaccines against tuberculosis, polio, diphtheria, pertussis, tetanus, hepatitis B, *Haemophilus influenzae type b*, pneumococcal disease, rotavirus, and measles-rubella; the malaria vaccine was introduced in 2025, after the survey.

### Study population

The study was nested within a larger, comprehensive parent evaluation designed to assess national routine immunization coverage and service uptake across Uganda using the WHO Vaccination Coverage Cluster Surveys Reference Manual (21) to enable sub-regional level inference. The study included children aged 12-23 months and their primary caregivers. For the parent study (not yet published), assuming 90% immunization coverage, 95% confidence, and 80% power, an effective sample size of 70 children aged 12-23 months per sub-region was required. To account for multi-stage sampling at district, enumeration area, and household levels, a conservative design effect of 1.5 was applied and squared, yielding an adjusted sample of 2,363 children and their caregivers across 15 sub-regions. Assuming one eligible child per five households and a 90% response rate (4), a total of 12,997 households were targeted and distributed across 165 enumeration areas nationally. A multi-stage sampling approach was used, employing simple random selection to identify one district from each sub-region. Within each selected district, enumeration areas (EAs) or villages were selected using probability proportional to size (PPS), with population size as the measure of size, using the 2014 Uganda National Population and Housing Census EA sampling frame. Within each selected EA, households were selected using systematic random sampling from village household lists. Where a selected household had more than one eligible child aged 12-23 months, one child was selected using simple random sampling (lottery method), and one caregiver was interviewed.

### Study variables and data collection tools

Data were collected using a structured electronic questionnaire programmed in KoboToolbox (KoboCollect; Kobo Inc., Cambridge, MA, USA). The tool was adapted from the WHO Vaccination Cluster Survey Reference Manual and incorporated items on socio-demographic characteristics, immunization history, household wealth index, and the Behavioral and Social Drivers (BeSD) of vaccination. The BeSD framework, developed by the WHO, assesses factors influencing vaccination behavior across four domains: thoughts and feelings (confidence in vaccine safety and benefits), social processes (family norms and trust in health workers), motivation (intention to vaccinate), and practical issues (access to vaccination services). These domains were used to examine social and behavioral factors associated with caregivers’ intention to vaccinate their children. The questionnaire also captured caregiver characteristics (residence, age, gender, occupation, religion, tribe, marital status, education level, household size, income, knowledge of immunization schedules, and sources of information/medium of communication) and child characteristics (relationship to the caregiver, birth order, sex, date of birth, immunization history, and history of chronic illness).

The primary outcome was intention to vaccinate, defined as a caregiver’s expressed willingness to have their child receive all vaccines recommended in the national immunization schedule. Caregivers were asked, “Do you intend to vaccinate your child with all the recommended vaccines?” with three response options: all, some, or none. For analysis, responses were dichotomized as intend to fully vaccinate (“all”) versus do not intend to fully vaccinate (“some” or “none)”, reflecting the study’s focus on complete adherence to the recommended vaccination schedule. Caregivers selecting “some” or “none” were therefore considered not to have full intention to vaccinate.

Predictor variables included: (a) social demographics (e.g., age, sex of caregiver and child, residence type [Kampala, other urban, rural], occupation, education [none, primary, secondary, tertiary], religion, marital status, and wealth quintile); (b) thoughts and feelings (confidence in vaccine benefits, confidence in vaccine safety); (c) social process (family norms, peer norms, information on vaccines, trust in information about vaccines, trust in health workers); and (d) practical issues (affordability, knowledge of where to get vaccinated, appointment reminders, vaccine availability, vaccination service satisfaction). For BeSD indicators, we adopted the definitions from the “Behavioral and social drivers of vaccination: Tools and practical guidance for achieving high uptake” (16) (**S1 Table**).

### Data collection, research assistants’ and supervisors’ training, and quality assurance

We conducted face-to-face interviews with caregivers using a pre-tested electronic questionnaire. Trained research supervisors and assistants were recruited from the Uganda Public Health Fellowship Program, UNEPI, and the Infectious Diseases Institute, Kampala. All research assistants held at least a master’s degree and had prior experience conducting similar household surveys.

Before data collection, research teams underwent a two-day training on the study protocol and data collection tools. The questionnaire was pilot-tested in Makindye Division, Kampala City, which was not among the study sites. Makindye was selected for piloting because it has a diverse population, including Ugandan nationals and refugees, with multiple tribes and languages represented, making it suitable for assessing translation, comprehension, and flow of the tools.

To ensure consistency across study sub-regions, the questionnaire was translated into commonly spoken local languages by pairs of experienced enumerators proficient in the respective languages, using a back-translation approach. Throughout the survey period, daily virtual meetings were held to monitor field progress, address emerging challenges, and review data quality.

### Data management

All electronic data files of this survey were downloaded into Microsoft Excel. Data were cleaned by checking for inconsistencies, incomplete entries, and outliers, and necessary corrections were made before coding and analysis. Item non-response was negligible for all analysis variables except place of birth, which was not recorded for 521 (23.1%) children; these children were excluded from analyses of place of birth. Missing caregiver age (n=7) was set to the sample median. Following BeSD guidance, “don’t know” and “not sure” responses were classified as not meeting an indicator.

We developed a household wealth index by scoring households based on the variety and quantity of consumer goods they own, such as televisions and cars, as well as housing attributes like flooring and roofing materials. This scoring used principal component analysis. We then divided the national wealth into quintiles, ranking households by their scores and creating five equal segments, each representing 20% of the population.

We derived household sampling weights by multiplying the household response rates by the inverse of the selection probabilities across sampling stages. The household response rate was the percentage of selected households that completed the interview within each EA. For individual weights, we multiplied household weights by the inverse of individual response rates, which reflect the percentage of children aged 12-23 months interviewed in each sub-region. We normalized these weights by dividing each by the average of all individual weights, using them to calculate weighted proportions for categorical variables and to determine means and medians for continuous variables.

### Statistical analysis

The data were analyzed using Stata 17 (StataCorp, College Station, TX, USA). Descriptive analysis yielded frequencies and proportions for categorical data. We calculated the mean with standard deviation (SD) and median with interquartile range (IQR) for continuous data. Maps were generated using Quantum Geographic Information System (QGIS) software V3.42.1 (GNU General Public License) to demonstrate the sub-regional distribution of the proportion of caregivers willing to vaccinate their children with all the recommended vaccines.

We used weighted modified Poisson regression with robust standard errors adjusted for clustering by enumeration area to estimate prevalence ratios (PR) and their 95% confidence intervals (CI), given the common outcome. Candidate predictors were limited a priori to the BeSD indicators (S1 Table) and caregiver and child sociodemographic characteristics expected to influence vaccination decisions; immunization history variables were not considered because they follow, rather than precede, intention. Variables with p<0.2 in bivariable analysis were entered one at a time using forward selection and retained if they were statistically significant or changed the PR of a variable already in the model by ≥10%. Caregiver age and sex were included a priori as potential confounders, and caregiver education was included to examine an education gradient. Confidence in vaccine safety, a BeSD priority indicator, was retained irrespective of its p-value. Multi-category variables were assessed with joint Wald tests. In sensitivity analyses, we compared caregivers in the top response category (vaccines “very safe”; trust health workers “very much”) with all others, added sub-region fixed effects, and added household wealth quintile. Factors with a p<0.05 in the final model were considered statistically significant.

### Ethical approvals and consent for participation

The Ministry of Health, Uganda, provided administrative clearance to conduct this study as part of the routine national public health surveillance efforts to identify unimmunized and under-immunized children and associated factors for action. In line with the International Guidelines for Ethical Review of Epidemiological Studies (CIOMS, 1991) and US CDC policies, the activity was classified as a public health practice aimed at disease control, not human subjects research. The investigation was reviewed by the US CDC and conducted in accordance with applicable federal laws and CDC policy (e.g., 45 C.F.R. part 46; 21 C.F.R. part 56; 42 U.S.C. §241(d)). All procedures were approved by the US CDC Human Subjects Review Board (NIOSH IRB) and the Uganda Ministry of Health, following the principles of the Declaration of Helsinki. Informed verbal consent was obtained from participants aged ≥18 years, while parental/guardian consent and child assent were obtained for participants <18 years. Caregivers were not reimbursed for their participation. We conducted the interviews in private to ensure confidentiality, and the data were kept under password protection by the study team.

## Results

### Socio-demographic characteristics of children under two years and their caregivers, Uganda, 2024

A total of 2,254 caregivers of children aged 12-23 months participated in the study. The median age of the children was 17.0 months (Interquartile range: 14-20), and 51.9% (1,152) were female (**Table 1**). Caregivers were predominantly female (94.6%, 2,107) and had a median age of 28 years (IQR 23-34). Two-thirds of caregivers (67.6%, 1,819) resided in rural areas, 18.6% (322) in other urban areas, and 13.7% (113) in Kampala, and 75.2% (1899) reported subsistence-level livelihoods. More than half (56.8% [1,389]) had primary-level education, 29.5% (564) secondary, and 6.4% (101) tertiary education, and 83.8% (1,892) were married or cohabiting. (Table 1).

**Table 1:** Socio-demographic characteristics of children age 12-23 months and their caregivers, Uganda, 2024.

| **Variable** | **Frequency (Unweighted) (n=2254)** | **Weighted Percentage** |
|---|---|---|
| **Sex of the child** |  |  |
| Female | 1,152 | 51.9% |
| Male | 1,102 | 48.1% |
| **Median age of child (IQR), months** | 17(IQR: 14-20) |  |
| **Place of birth** |  |  |
| Facility | 1,536 | 60.1% |
| Home | 197 | 6.7% |
| Not recorded | 521 | 33.2% |
| **Sex of caregiver** |  |  |
| Female | 2,107 | 94.6% |
| Male | 147 | 5.4% |
| **Median caregiver age, years (IQR)** | 28 (23-34) |  |
| **Caregiver type** |  |  |
| Primary | 2,093 | 94.7% |
| Alternative | 161 | 5.3% |
| **Residence type** |  |  |
| Kampala | 113 | 13.7% |
| Other urban | 322 | 18.6% |
| Rural | 1,819 | 67.6% |
| **Occupation** |  |  |
| Subsistence livelihood | 1,899 | 75.2% |
| Informal employment | 245 | 16.3% |
| Formal employment | 110 | 8.5% |
| **Education of caregiver** |  |  |
| No education | 200 | 7.4% |
| Primary | 1,389 | 56.8% |
| Secondary | 564 | 29.5% |
| Tertiary | 101 | 6.4% |
| **Religion of caregiver** |  |  |
| Catholic | 778 | 35.9% |
| Anglican | 713 | 33.6% |
| Muslim | 356 | 11.4% |
| Pentecostal/Born again | 304 | 14.0% |
| ¥Others | 103 | 5.1% |
| **Marital status of caregiver** |  |  |
| Married/Living together | 1,892 | 83.8% |
| Separated/Divorced | 169 | 7.7% |
| Widowed | 70 | 2.6% |
| Never married | 123 | 5.9% |

*¥Orthodox, traditional, cults, atheists, Seventh Day Adventist. Place of birth not recorded for 521 children*

### Behavioral and social drivers of vaccination among caregivers of children aged 12-23 months, Uganda, 2024

Overall, 90.5% (95% CI: 87.9-92.5) of caregivers intended to vaccinate their children with all recommended vaccines **(Table 2)**. However, there were sub-regional disparities ranging from 81.8% in Kampala to 100% in Kigezi **(S2 Fig).**

**Table 2:** Behavioral and social drivers (BeSD) of vaccination among caregivers of children aged 12-23 months, Uganda, 2024.

| **Domain** | **Variable** | **n** | **Weighted Percentage** | **95% CI** |
|---|---|---|---|---|
| **Motivation** | Intention to get the child fully vaccinated | 2,066 | 90.5 | (87.9–92.5) |
| **Thoughts and Feelings** | Had confidence in vaccine benefits | 2,177 | 96.7 | (95.0–97.8) |
|  | Had confidence in vaccine safety | 2,021 | 90.7 | (88.1–92.8) |
| **Practical issues** | Had knowledge of where to get vaccinated | 2,214 | 97.9 | (97.0–98.6) |
|  | Did not pay to access vaccination at health facilities | 2,072 | 91.3 | (88.4–93.5) |
|  | Could afford vaccination costs (n=637 who incurred costs) | 340 | 59.4 | (51.3–67.0) |
|  | Received appointment reminders | 1,562 | 67.7 | (62.0–72.9) |
|  | Never turned away when seeking vaccination | 1,880 | 84.5 | (81.5–87.0) |
|  | Found vaccination services easy to access | 1,915 | 86.7 | (82.0–90.3) |
|  | Satisfied with vaccination service | 2,032 | 90.3 | (87.5–92.6) |
|  | Positive family norms | 2,144 | 93.8 | (91.3–95.6) |
| **Social Process** | Positive peer norms | 1,992 | 87.9 | (84.4–90.7) |
|  | Received information on vaccines | 2,062 | 89.6 | (85.4–92.8) |
|  | Trusted information about vaccines | 2,056 | 90.1 | (86.8–92.7) |
|  | Religious leaders supported child vaccination | 2,117 | 92.7 | (90.4–94.5) |
|  | Had trust in health workers | 2,115 | 94.5 | (92.5–96.0) |
|  | Health workers recommended vaccination | 2,021 | 90.2 | (87.0–92.7) |
|  | Caregiver had autonomy | 1,942 | 85.6 | (82.2–88.5) |
|  | Caregiver received information on next appointment | 2,135 | 94.8 | (93.2–96.0) |

*Indicators reflect caregivers’ reported experiences or perceptions as defined in the questionnaire. The operational definition of each indicator is provided in Supplementary Table 1 “Don’t know” and “not sure” responses were classified as not meeting an indicator. Weighted percentages and 95% CIs account for clustering by enumeration area.*

Confidence in vaccine benefits was nearly universal at 96.7%, with 90.7% expressing confidence in vaccine safety. Positive social influences around vaccination were very high, including having positive family norms around vaccination (93.8%), positive peer norms (87.9%), trust in vaccine information (90.1%), and trust in health workers (94.5%). Most reported vaccine endorsement or recommendations from religious leaders (92.7%) and health workers (90.2%) (Table 2).

With regards to practical Issues, nearly all knew where to vaccinate (97.9%) and most expressed service satisfaction (90.3%), although fewer reported receiving appointment reminders (67.7%).

### Factors associated with intention to vaccinate among caregivers of children aged 12-23 months, Uganda, 2024

In bivariate analysis, caregiver type, place of residence (Kampala, other urban, rural), confidence in vaccine benefits and safety, service satisfaction, positive family and peer norms, receipt of vaccine information, trust in vaccine information, trust in health workers, and caregiver age ≥60 years were associated with intention to vaccinate. Caregiver sex, caregiver education, place of birth, and having been turned away when seeking vaccination were not significantly associated with intention to vaccinate (Table 3).

**Table 3:** Factors associated with intention to vaccinate among caregivers of children aged 12-23 months, Uganda, 2024.

| **Variable** | **Intention to vaccinate** |  | **Crude PR (95% CI)** | **P-value** | **Adjusted PR (95%CI)** | **Adjusted P-value** |
|  | **n** | **(%)** |  |  |  |  |
|---|---|---|---|---|---|---|
| **Place of birth** |  |  |  |  |  |  |
| Facility | 1,424 | 91.6 | 1.04 (0.98-1.11) | 0.21 | — | — |
| Home | 174 | 88.1 | Ref |  |  |  |
| **Age of caregiver in years** |  |  |  |  |  |  |
| 15-24 | 697 | 90.8 | Ref |  | Ref |  |
| 25-39 | 1,135 | 90.9 | 1.00 (0.96-1.04) | 0.99 | 1.00 (0.96-1.04) | >0.99 |
| 40-59 | 196 | 85.8 | 0.94 (0.88-1.02) | 0.14 | 0.95 (0.87-1.04) | 0.26 |
| ≥60 | 38 | 96.3 | 1.06 (1.00-1.12) | 0.03 | **1.10 (1.01-1.20)** | **0.02** |
| **Sex of caregiver** |  |  |  |  |  |  |
| Female | 1,929 | 90.5 | 1.01 (0.92-1.11) | 0.78 | 1.01 (0.93-1.10) | 0.75 |
| Male | 137 | 89.3 | Ref |  | Ref |  |
| **Caregiver type** |  |  |  |  |  |  |
| Primary | 1,909 | 90.1 | 0.93 (0.89-0.97) | <0.001 | **0.92 (0.87-0.97)** | **0.002** |
| Not Primary | 157 | 97.4 | Ref |  | Ref |  |
| **Residence type** |  |  |  |  |  |  |
| Kampala | 92 | 81.8 | Ref |  | Ref |  |
| Other urban | 287 | 89.0 | 1.09 (0.97-1.22) | 0.14 | 1.03 (0.94-1.14) | 0.50 |
| Rural | 1,687 | 92.6 | 1.13 (1.03-1.25) | 0.01 | **1.08 (1.01-1.17)** | **0.03** |
| **Education of caregiver** |  |  |  |  |  |  |
| No education | 174 | 85.2 | Ref |  | Ref |  |
| Primary | 1,282 | 91.1 | 1.07 (0.97-1.18) | 0.19 | 1.07 (0.97-1.19) | 0.19 |
| Secondary | 523 | 91.9 | 1.08 (0.96-1.21) | 0.20 | 1.10 (0.98-1.24) | 0.12 |
| Tertiary | 87 | 84.0 | 0.99 (0.86-1.13) | 0.83 | 1.01 (0.89-1.14) | 0.88 |
| **Confidence in vaccine benefits** |  |  |  |  |  |  |
| Confident | 2,013 | 91.3 | 1.37 (1.14-1.66) | 0.001 | — | — |
| Not Confident | 53 | 66.5 | Ref |  |  |  |
| **Confidence in vaccine safety** |  |  |  |  |  |  |
| Confident | 1,899 | 92.3 | 1.27 (1.12-1.45) | <0.001 | 1.13 (1.00-1.27) | 0.06 |
| Not Confident | 167 | 72.4 | Ref |  | Ref |  |
| **Never turned away when seeking vaccination** |  |  |  |  |  |  |
| Yes | 1,745 | 90.9 | Ref |  | — | — |
| No | 321 | 88.0 | 0.97 (0.91-1.03) | 0.29 | — | — |
| **Service satisfaction** |  |  |  |  |  |  |
| Yes | 1,893 | 91.7 | 1.16 (1.05-1.29) | 0.004 | — | — |
| No | 173 | 78.9 | Ref |  |  |  |
| **Social Process** |  |  |  |  |  |  |
| **Family norms (Favorable)** |  |  |  |  |  |  |
| Yes | 1,984 | 91.8 | 1.30 (1.14-1.48) | <0.001 | **1.17 (1.03-1.33)** | **0.02** |
| No | 82 | 70.6 | Ref |  | Ref |  |
| **Peer norms (Favorable)** |  |  |  |  |  |  |
| Yes | 1,843 | 91.8 | 1.14 (1.02-1.26) | 0.02 | — | — |
| No | 223 | 80.8 | Ref |  |  |  |
| **Received Vaccination Information** |  |  |  |  |  |  |
| Yes | 1,907 | 91.6 | 1.13 (1.04-1.23) | 0.003 | — | — |
| No | 159 | 81.0 | Ref |  |  |  |
| **Trust in information about vaccines** |  |  |  |  |  |  |
| Yes | 1,910 | 91.3 | 1.11 (1.01-1.22) | 0.03 | — | — |
| No | 156 | 82.4 | Ref |  |  |  |
| **Trust in health workers** |  |  |  |  |  |  |
| Yes | 1,973 | 92.0 | 1.43 (1.18-1.73) | <0.001 | **1.28 (1.08-1.53)** | **0.006** |
| No | 93 | 64.3 | Ref |  | Ref |  |

n, number of caregivers intending to fully vaccinate; %, weighted percentage intending within the category; PR, prevalence ratio. Adjusted PRs are from one model including confidence in vaccine safety, trust in health workers, caregiver type, family norms, residence, caregiver education, age, and sex; — indicates a variable not retained in the final model. Standard errors account for clustering by enumeration area. Place of birth excludes 521 children whose place of birth was not recorded. Joint Wald tests (adjusted): residence p=0.02, education p=0.44, caregiver age p=0.04.

In multivariable analysis, caregivers who trusted health workers were more likely to intend to vaccinate their children than those who did not (92.0% versus 64.3%; aPR=1.28, 95% CI: 1.08-1.53; p=0.006). Intention was also higher among caregivers with favorable family norms (91.8% versus 70.6%; aPR=1.17, 95% CI: 1.03-1.33; p=0.017). Caregivers confident in vaccine safety had higher intention than those who were not (92.3% versus 72.4%), but the adjusted association was of borderline significance (aPR=1.13, 95% CI: 1.00-1.27; p=0.057). Primary caregivers were less likely to intend to vaccinate than non-primary caregivers (90.1% versus 97.4%; aPR=0.92, 95% CI: 0.87-0.97; p=0.002). Compared with caregivers in Kampala (81.8%), intention was higher among rural caregivers (92.6%; aPR=1.08, 95% CI: 1.01-1.17; p=0.027) but not significantly different among caregivers in other urban areas (89.0%; aPR=1.03, 95% CI: 0.94-1.14; p=0.50). Caregivers aged ≥60 years had higher intention than those aged 15-24 years (aPR=1.10, 95% CI: 1.01-1.20; p=0.023). Education was not associated with intention after adjustment (joint p=0.44), although intention was lowest among caregivers with no education (85.2%) and those with tertiary education (84.0%) (Table 3).

In sensitivity analyses, when caregivers who considered vaccines “very safe” were compared with all others, confidence in vaccine safety was strongly associated with intention (aPR=1.16, 95% CI: 1.09-1.25), and trust in health workers (“very much” versus all others) remained associated (aPR=1.14, 95% CI: 1.04-1.24). Sub-region remained strongly associated with intention after adjustment for all model variables (joint p<0.001), and the association with rural residence was no longer significant once sub-region was included (aPR=1.03, 95% CI: 0.97-1.09). Household wealth quintile was not associated with intention (joint p=0.21).

## Discussion

Intention to vaccinate among caregivers of children aged 12–23 months was high, with nine in ten caregivers reporting intention to complete all recommended childhood vaccinations. However, the 2022 Uganda Demographic and Health survey reported that 63% of children aged 12–23 months had received all basic vaccinations, with coverage ranging from 33% in Karamoja to 84% in Kigezi(4). Although these findings measure different outcomes and relate to different survey periods and populations, they illustrate the distinction between caregivers’ stated intention and actual vaccination coverage. Previous studies in Uganda have documented barriers that may impede vaccination, including long travel distances, transport costs, irregular outreach services, vaccine stock-outs, missed opportunities for vaccination, inadequate information, long waiting times, and competing household priorities (6, 22-24). Improving vaccination coverage in Uganda therefore requires translating positive caregiver intentions into completed vaccinations by addressing both behavioral and service-delivery barriers.

Caregivers confident in vaccine safety were more likely to intend to complete their children’s vaccinations, consistent with findings from other African settings, where perceptions of vaccine safety strongly influence vaccination attitudes and uptake (6, 7, 25). After adjustment, this association was of borderline significance; however, it was strong when caregivers who considered vaccines “very safe” were compared with all others, suggesting that strong, rather than moderate, confidence in vaccine safety distinguishes caregivers who intend to complete vaccination. Concerns about adverse events, vaccine ingredients, and the processes through which vaccines are developed and tested can reduce willingness to vaccinate, especially when amplified by misinformation within communities (6, 7, 25). Immunization programs should therefore strengthen risk communication and community engagement strategies that provide clear, transparent, and timely information on vaccine safety through trusted channels, particularly health workers and community structures (2, 16).

Trust in health workers was the strongest correlate of intention to vaccinate, underscoring the central role of health workers as trusted sources of vaccine information. This finding is consistent with evidence from Uganda and other African settings, where health workers strongly influence caregivers’ vaccination decisions, often more than mass media or institutional messages (6, 8, 26). Trust in health workers reflects the social nature of vaccination decisions, where interpersonal communication, perceived competence, empathy, and respectful care can influence caregivers’ confidence and motivation to vaccinate (9). While family members, peers, and religious leaders may also shape vaccination attitudes, their influence can be strengthened when aligned with accurate health worker messaging (3, 25). Investing in health worker communication skills, supportive supervision, workload management, and partnerships with community and religious leaders can help ensure that communities receive consistent pro-vaccination messages (2, 16).

Caregivers whose close family and friends wanted their child to be vaccinated were also more likely to intend to vaccinate. This suggests that vaccination decisions are made within households rather than by caregivers alone, and that engaging fathers, grandparents, and other household decision-makers in immunization communication may reinforce caregivers’ intentions (27).

Primary caregivers, who were predominantly mothers, had a slightly lower intention to vaccinate than non-primary caregivers such as grandparents, older siblings, aunts, or guardians. Although the magnitude of this association was modest, it was an unexpected finding because previous studies in Uganda and elsewhere have generally reported higher vaccination uptake among children under the care of their biological mothers (28). One possible explanation is that primary caregivers may perceive greater responsibility for potential adverse events and therefore weigh vaccine safety concerns more heavily for their own children than other caregivers. However, this hypothesis was not explored in the present study and should be interpreted cautiously. Given the small effect size and high overall intention to vaccinate, further qualitative studies are needed to better understand differences in vaccination decision-making between primary and non-primary caregivers (16).

Intention to vaccinate was lowest in Kampala (81.8%) and highest in rural areas (92.6%), consistent with other findings from Uganda (29). Neither caregiver education, household wealth, nor separating Kampala from other urban areas explained this difference after adjustment, and the association with rural residence disappeared when sub-region was controlled for. This suggests that contextual sub-regional factors not captured by individual BeSD indicators drive much of the geographic variation in intention; low intention was not confined to urban settings, as shown by the South Central (82.3%) and Bunyoro (84.1%) sub-regions. Intention was also lowest at both extremes of education. Lower intention among the most educated is consistent with reports of vaccine hesitancy concentrated among highly educated populations elsewhere (30), although with only 101 tertiary-educated caregivers our study was underpowered to test this. Additional research is needed to understand why intention is lower in Kampala and in some predominantly rural sub-regions.

## Limitations

This study applied the BeSD framework across Uganda’s 15 health regions and included a large sample. However, several limitations should be considered. First, although the study covered all 15 health regions, only one district per sub-region was included, which may not fully capture intra-regional variation in socio-economic characteristics and immunization performance across districts; in Kampala, only one division (Rubaga) was sampled. This may introduce cluster-level bias and result in over- or under-estimation; therefore, findings should be interpreted cautiously and not generalized to the national population. The cross-sectional design limits causal inference, while self-reported data may be subject to social desirability bias. In a setting where most caregivers favor vaccination, strong social norms may have led caregivers with doubts to report favorable attitudes and full intention, which would inflate intention and attenuate associations toward the null. The outcome was dichotomized as intention to vaccinate with all recommended vaccines versus intention to vaccinate with some or none. Combining the latter two groups may have obscured differences between caregivers who intended to vaccinate their children partially and those who did not intend to vaccinate at all. Analyses distinguishing these categories could provide additional insight into the extent and nature of incomplete vaccination intentions. The intention item asked whether caregivers intended to give “all the recommended vaccines”; in the presence of strong pro-vaccination norms, this wording may have encouraged an all-or-nothing response and under-captured vaccine-specific hesitancy, although 188 caregivers (8.3%) reported intending to give only some or none. Place of birth was not recorded for 23% of children. Finally, the study was conducted before the introduction of the malaria vaccine in Uganda; therefore, the findings may not reflect behavioral or social drivers following the introduction of additional vaccines into the routine immunization schedule.

## Conclusion

This study found that most caregivers of children aged 12–23 months surveyed across Uganda’s 15 health regions intended to complete their children’s recommended vaccinations. Intention was associated with trust in health workers, favorable family norms, caregiver type, and place of residence, and was lowest in Kampala; strong confidence in vaccine safety also distinguished caregivers who intended to fully vaccinate. These findings highlight the need to strengthen vaccine confidence and health worker communication while ensuring that positive intentions translate into completed vaccinations through reliable accessible, and acceptable immunization services. Immunization programs should combine context-specific communication and community engagement with efforts to address service-delivery barriers, including missed opportunities for vaccination, vaccine unavailability, unreliable outreach services, and the time and transport costs associated with accessing services. Given that only one district was selected per health region, the findings should be interpreted cautiously and should not be generalized to the national population.

## Acknowledgements

We would like to express our gratitude to the Ministry of Health, particularly the Uganda Expanded Program on Immunization (UNEPI), the Global Alliance for Vaccines and Immunization (GAVI), the Infectious Diseases Institute, and the Uganda Public Health Fellowship Program for their valuable technical guidance. We also extend our thanks to the District Health Teams for their commitment and support throughout this investigation. We also acknowledge the US Center for Disease Control and Prevention (CDC) who funded the study under the Strengthening Partnerships for Preparedness and Response in Uganda project Grant Number GH000045.

## Disclaimer

The findings and conclusions presented in this report are those of the authors and do not necessarily reflect the official views of the Centers for Disease Control and Prevention.

## Abbreviations

aPR: Adjusted Prevalence Ratio
CI: Confidence Interval
DEFF: Design Effect
UDHS: Uganda Demographic and Health Survey
EA: Enumeration Area
EPI: Expanded Program on Immunization
HCW: Health Care Worker
IA2030: Immunization Agenda 2030
MoH: Ministry of Health
PR: Prevalence Ratio
QGIS: Quantum Geographic Information System
UNICEF: United Nations Children’s Fund
WHO: World Health Organization

## Author contributions

Conceptualization: N.M, Y.N, B.K, D.K, Y.W, D.M.B, F.K, M.K

Methodology: N.M, Y.N, B.K, D.K, MK, D.M.B, F.K

Formal analysis: N.M, Y.N, D.M

Data curation: N.M, Y.N, D.M, S.N, A.N, E.E, P.A

Investigation: N.M, Y.N, D.M, S.N, A.N, E.E, P.A

Writing Original draft: N.M

Writing, review, and editing: N.M, I.S, B.K, M.R, M.K, D.M.B, A.R.A.

Supervision: N.M

## Data availability

The datasets generated and analyzed during this study are the property of the Infectious Diseases Institute and are not publicly available to protect participant confidentiality. Data can be made available from the corresponding author upon reasonable request, subject to approval by the Infectious Diseases Institute.

## Consent for publication

Not applicable.

---

**S1 Fig:**
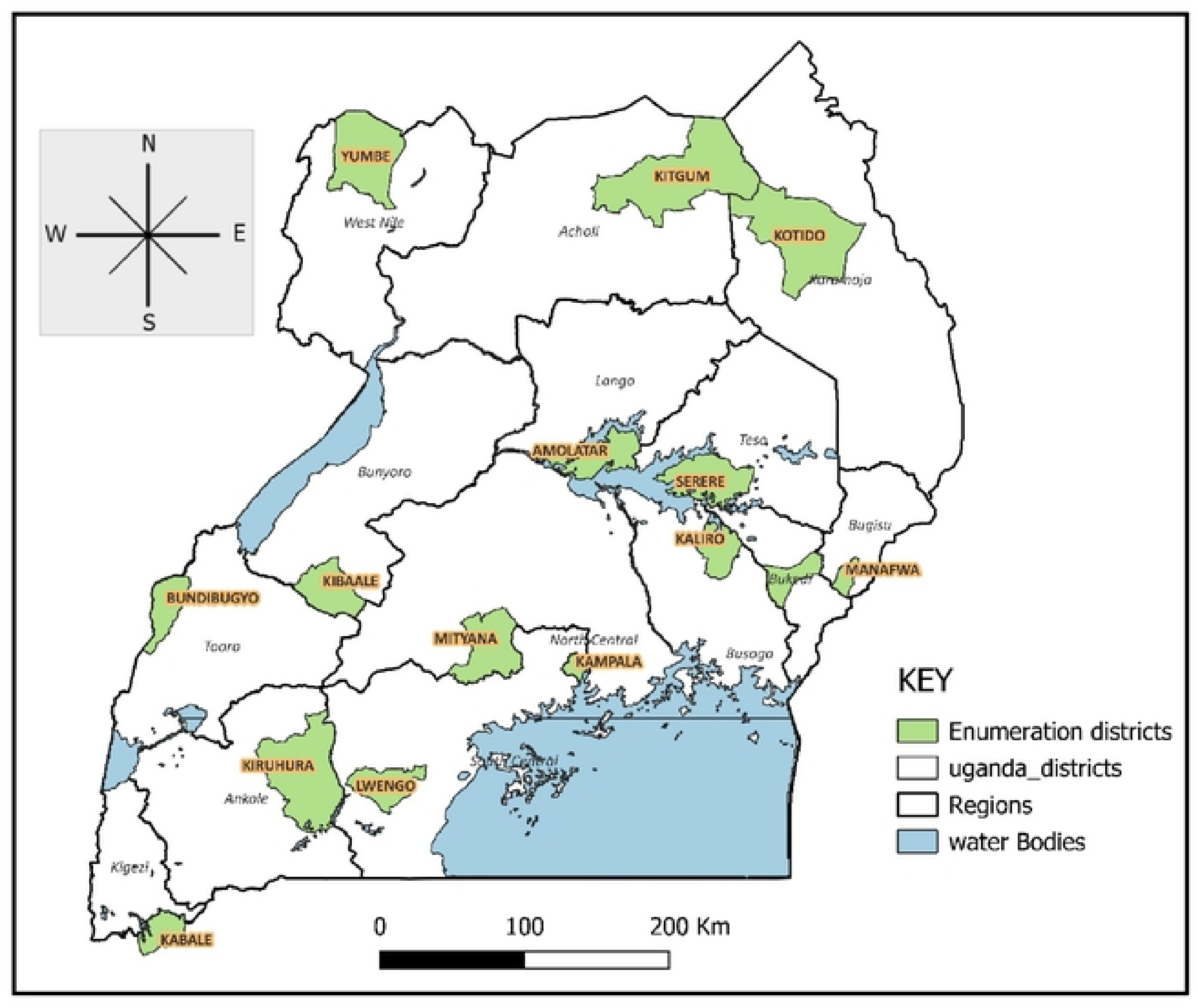
Districts by subregion selected for the survey of intention to vaccinate among caregivers of children aged 12-23 months, Uganda, 2024.

**S1 Table:** Indicator definitions for behavioral and social drivers of intention to vaccinate among caregivers of children aged 12-23 months, Uganda, 2024.

| **Indicator** | **Definition** |
|---|---|
| Confidence in vaccine benefits | Percentage of caregivers who said that vaccines were "moderately" or "very" important for their child's health |
| Confidence in safety of vaccines | Percentage of caregivers who said that vaccines were "moderately" or "very" safe for their child |
| Intention to get child vaccinated | Percentage of caregivers who said they wanted their child to get "all" of the recommended vaccines |
| Knowledge of where to get vaccinated | Percentage of caregivers who said they knew where to get their child vaccinated |
| Affordability | Percentage of caregivers who said vaccination is "moderately" or "very" easy to pay for vaccination services |
| Received recall/Appointment reminder | Percentage of caregivers who had ever been contacted by a VHT/HCW about child being due for vaccination |
| Never turned away when seeking vaccination | Percentage of caregivers who had never been turned away when they took their children for vaccination |
| Ease of access | Percentage of caregivers who said it was “moderately” or “very much easy” to get vaccination services |
| Service satisfaction | Percentage of caregivers who said they were “moderately satisfied”, or “very satisfied” with vaccination services |
| Family norms (favorable) | Percentage of caregivers who said most of their close family and friends wanted their child to be vaccinated |
| Peer norms (favorable) | Percentage of caregivers who said they think most caregivers they knew get their child vaccinated |
| Trust in information about vaccines | Percentage of caregivers who say they trust information on vaccines “Very much” or “Somewhat” |
| Received information on vaccines | Percentage of caregivers who had ever received information about childhood vaccination |
| Religious leaders support for child vaccination | Percentage of caregivers who said religious leaders support child vaccination |
| Trust in health workers | Percentage of caregivers who say they trust the health workers who give vaccines |
| Health workers’ recommendation | Percentage of caregivers who said they have heard a health worker recommend vaccines for a child |
| Caregivers autonomy | Percentage of caregivers who said they would require permission to anyone for child vaccination |

**S2 Fig.**
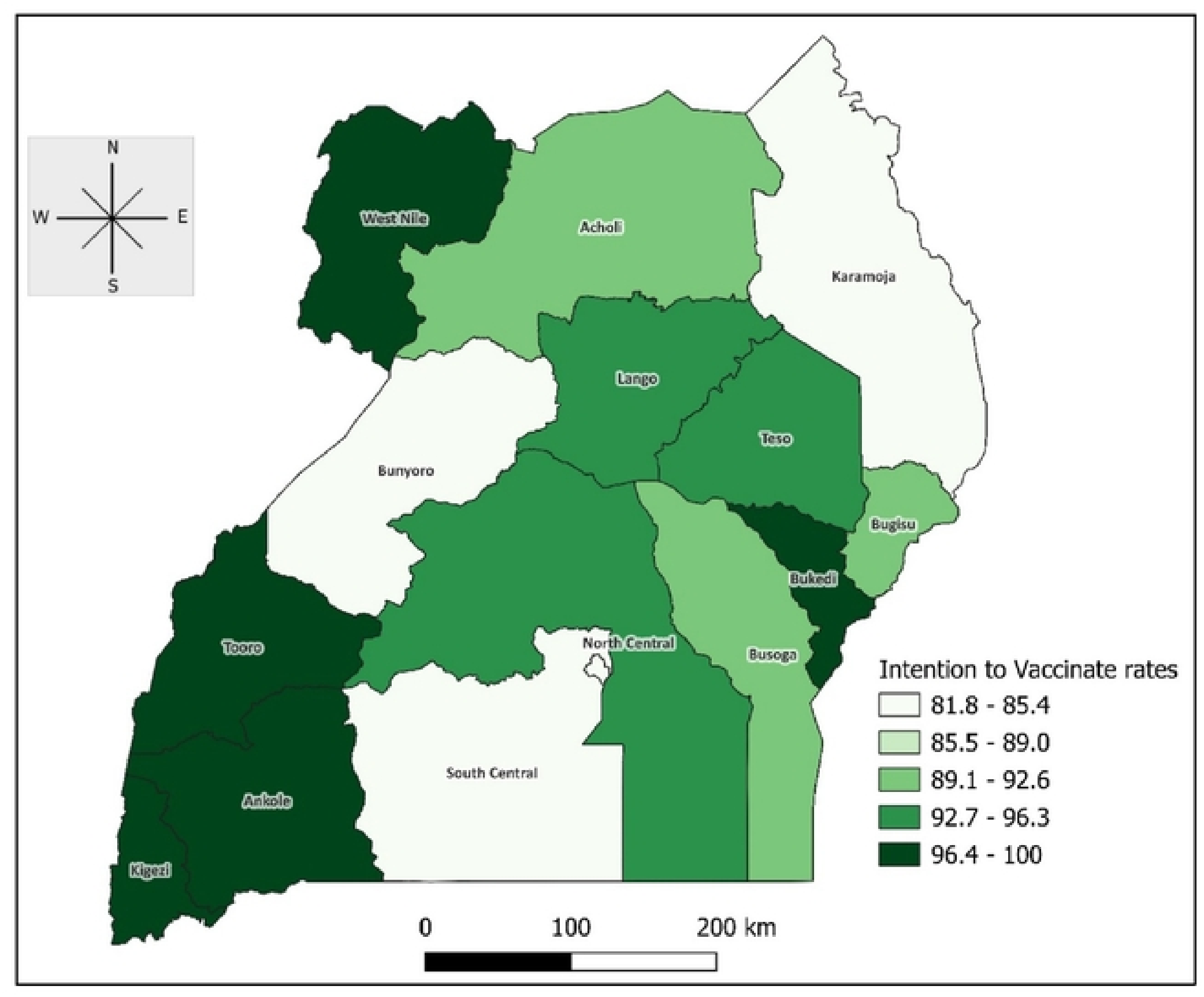
Intention to vaccinate proportion by subregion among caregivers of children aged 12-23 months, Uganda, 2024.

